# Protocol for a cluster-randomized trial of an artificial intelligence clinical decision support tool for preoperative blood management

**DOI:** 10.64898/2026.12.03.26369592

**Authors:** Sunny S. Lou, Stephen Gregory, Nicole Ingold, Daphne Lew, Charles Goss, Elise Eiden, Owen Phelps, Carrie Burk, Kristen Roles, Ronald Jackups, Suzanne Thibodeaux, Jing Li, Benjamin Kozower, Michael Avidan, Sachin Kheterpal, Thomas Kannampallil

**Author notes:** Corresponding Author*, Sunny S. Lou, Assistant Professor, Department of Anesthesiology, Washington University School of Medicine.

## Abstract

**Background:** Preoperative type and screen (T&S) testing facilitates the timely provision of compatible red blood cells (RBCs) during surgery. However, excessive testing is common, costly, and contributes to blood waste. S-PATH, an electronic health record–integrated Artificial Intelligence (AI)-based decision support tool, provides personalized estimates of surgical transfusion risk and recommendations for preoperative T&S testing.

**Methods:** This single-center, cluster-randomized hybrid type 1 effectiveness-implementation trial evaluates whether clinician access to S-PATH reduces preoperative T&S ordering while maintaining safe blood preparation. Clinicians in a preoperative assessment clinic are randomized to S-PATH access or usual care, using a staged early-versus-delayed rollout among nurse practitioners and concurrent randomization of rotating intern physicians. The primary effectiveness outcome is preoperative T&S ordering, and the principal safety outcome is intraoperative RBC transfusion without a valid preoperative T&S. Secondary analyses evaluate whether S-PATH shifts clinician decisions toward its recommendations, whether this effect differs when S-PATH recommends obtaining versus foregoing testing, and how observed clinician + S-PATH decisions compare with consistent application of the S-PATH recommendation strategy alone. Clinician experience, implementation barriers and facilitators, and hospital resource use and cost are also evaluated.

**Conclusion:** This pragmatic trial evaluates S-PATH as integrated clinical decision support within routine preoperative care, where clinicians retain autonomy and responsibility over T&S ordering decisions. By examining effectiveness, safety, and clinician–AI interaction, this study assesses whether S-PATH can reduce unnecessary testing while maintaining safe blood preparation. These findings may inform both preoperative testing practice and the broader use of AI-based decision support.

**Trial registration:** ClinicalTrials.gov NCT07223853

**Highlights:**

- S-PATH evaluates personalized transfusion-risk decision support for preoperative testing.
- Clinicians receive S-PATH recommendations while retaining final ordering responsibility.
- Hybrid type 1 trial: evaluating effectiveness, safety, and implementation.
- Primary outcome: preoperative type and screen ordering.
- Secondary outcomes: safety, clinician–AI interaction, implementation, and cost.

## 1. Background and rationale

Surgical bleeding can require timely red blood cell (RBC) transfusion to maintain oxygen delivery and prevent bleeding-associated morbidity and mortality.^1^ Safe provision of RBCs requires pretransfusion testing, including determination of the patient’s ABO/Rh blood type and screening for clinically relevant RBC alloantibodies.^2,3^ Completing this testing before surgery can reduce delays when transfusion is needed.^4,5^ However, most surgical patients do not require intraoperative transfusion,^6^ and routine preoperative testing in low-risk patients consumes laboratory resources, adds procedural risk, and increases health care costs.^7,8^

The current standard of care (e.g., Maximum Surgical Blood Ordering Schedule [MSBOS]) seeks to target preoperative blood preparation according to historical procedure-specific transfusion rates,^9,10^ but does not account for substantial heterogeneity in risk among patients undergoing the same procedure.^11^ S-PATH is an artificial intelligence (AI)-based clinical decision support system that estimates the personalized risk of intraoperative RBC transfusion using patient demographics, comorbidities, preoperative laboratory values, and procedural characteristics.^12^ The model was developed using more than 3 million surgical cases and subsequently externally validated at 45 additional medical centers.^6,13^ In prior validation, S-PATH recommended substantially fewer preoperative type and screen (T&S) tests than conventional approaches while maintaining high sensitivity for identifying patients who required intraoperative red-cell transfusion.

Although these findings establish the predictive performance and generalizability of S-PATH, they do not offer any evidence about whether providing AI-based recommendations to clinicians improves clinical decision-making. The effectiveness of clinical decision support depends not only on model performance but also on successful workflow integration and how clinicians respond to its recommendations.^14,15^ We therefore designed the S-PATH trial to evaluate the effectiveness and safety of providing S-PATH transfusion risk predictions and T&S recommendations during routine preoperative care.

## 2. Objectives

### 2.1 Primary objective

The primary objective is to determine the effect of clinician access to S-PATH on preoperative T&S ordering among eligible surgical cases. We hypothesize that access to S-PATH will reduce preoperative T&S ordering compared with usual care.

### 2.2 Secondary effectiveness and safety objectives

Secondary effectiveness objectives are to determine the effect of S-PATH access on the frequency of having a valid T&S at the start of surgery and on intraoperative allogeneic red-cell transfusion.

The principal safety objective is to determine whether S-PATH availability is associated with an increased frequency of intraoperative RBC transfusion without a valid preoperative T&S. Additional safety outcomes include emergency-release RBC utilization, transfusion reactions, and near-miss events.

### 2.3 Implementation objectives

Implementation analyses evaluate whether access to S-PATH shifts clinicians’ ordering decisions toward S-PATH recommendations, characterize patterns and predictors of clinician-S-PATH concordance, examine clinician-AI interaction, and assess clinicians’ perceptions of S-PATH usability, understanding, and trust. Exploratory hospital-perspective analyses of resource use and costs are also planned.

## 3. Methods

### 3.1 Study design

The S-PATH trial is a prospective, open-label, single-center cluster-randomized controlled trial in which clinicians working in a preoperative assessment clinic are randomized to S-PATH availability or usual care. Clinician participants include nurse practitioners (NPs), who provide longitudinal staffing in the clinic, and intern physicians, who rotate through the clinic for approximately one month. The study is clustered at the clinician level, with clinicians serving as the units of enrollment and randomization and eligible surgical cases serving as the primary units of analysis. The study uses a hybrid type 1 effectiveness-implementation design,^16^ with primary emphasis on clinical effectiveness and safety and secondary evaluation of implementation.

Because NPs participate throughout the study period, the NP cohort uses a randomized staged rollout in which NPs are assigned to early or delayed access to S-PATH across three study phases, each 3 months in length, resembling a two-sequence stepped-wedge design (Figure 1). In Phase I, all participating NPs provide usual care (i.e., the current standard of care, section 3.5) without access to S-PATH. In Phase II, early-access NPs receive S-PATH while delayed-access NPs continue usual care. In Phase III, delayed-access NPs also receive S-PATH. A one-month wash-in period precedes clinical use for each NP group, during which clinicians can view S-PATH predictions for familiarization and training but are instructed not to use them for clinical decision-making.

**Figure 1.**
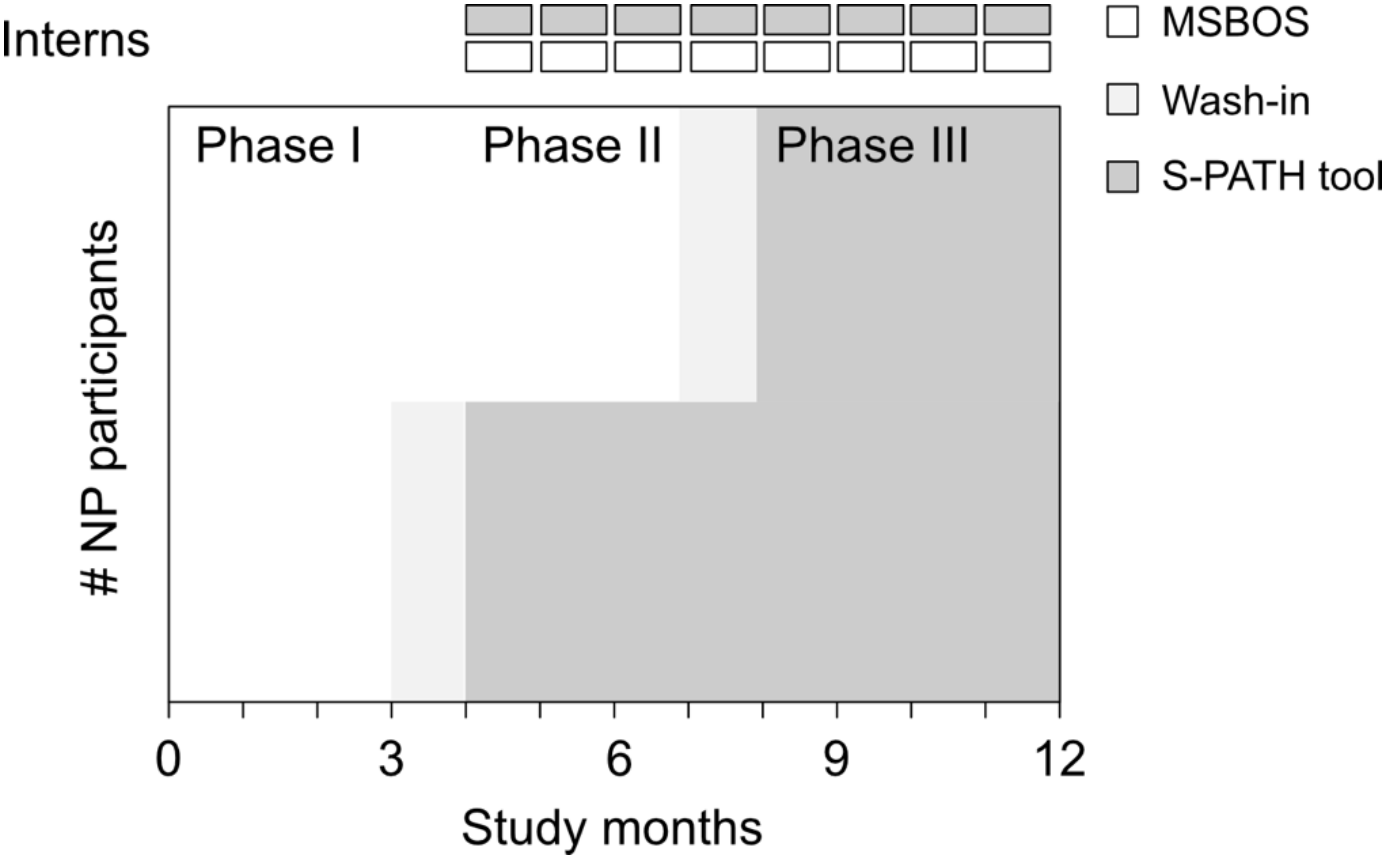
S-PATH trial design. NPs were randomized to early or delayed S-PATH access across three study phases, with a wash-in period preceding intervention exposure. Intern physicians were randomized 1:1 to S-PATH or usual care during individual monthly rotations in Phases II and III. MSBOS, Maximum Surgical Blood Ordering Schedule; NP, nurse practitioner.

Because intern physicians participate for only a single rotation, staged early-versus-delayed access is not feasible; interns are instead randomized concurrently to S-PATH availability or usual care for the duration of their rotation, starting in Phase II.

### 3.2 Study setting

This study is conducted at Washington University School of Medicine and Barnes-Jewish Hospital (BJH) in St. Louis, Missouri, a large tertiary-care academic medical center. The study is conducted within the Center for Preoperative Assessment and Planning (CPAP), an outpatient clinical service that evaluates approximately 90% of elective surgical patients undergoing surgery at BJH. This setting was chosen because most preoperative blood orders are placed during the preoperative assessment visit. Clinicians (NPs or intern physicians) evaluate patients independently, with oversight from an attending anesthesiologist. Patients are assigned to clinicians based on availability, and clinicians do not specialize in specific surgical areas.

### 3.3 Participants and eligibility

The study participants are clinicians (NPs, intern physicians) working in the preoperative assessment clinic. Clinicians provide written informed consent before participation. NP participants are enrolled at the start of the study. All NPs employed at study start will be eligible; NPs who are hired after study initiation will be excluded. Intern physicians rotating in the clinic are only eligible for enrollment during Phases II and III of the study, to align the periods where there are clinicians exposed to S-PATH.

Surgical cases are included if the patient is evaluated in the preoperative assessment clinic by a participating clinician and the surgery occurs in one of the main operating rooms at BJH. Cases are only included if the patient has a model prediction at the time of the preoperative visit. Cases are excluded if the patient has a known history of RBC alloantibodies or autoantibodies (because compatible blood preparation is anticipated to require additional time), is pregnant (due to population-specific considerations for pretransfusion testing), or if the case occurs outside the main operating rooms, including those at other hospitals or remote procedural locations (because of differing workflows for blood availability).

The primary unit of analysis is the eligible surgical case. A patient may contribute more than one observation if separate surgeries are preceded by distinct qualifying preoperative clinic assessments.

### 3.4 Randomization and blinding

NPs are randomized 1:1 to early or delayed S-PATH access using covariate-constrained randomization.^17^ Randomization was constrained to improve balance with respect to clinician age, preoperative clinic experience (<1, 1–2, 3–4, or ≥5 years), and volume of in-person preoperative assessments during the three months before study initiation.

Additional details of the constrained-randomization procedure are provided in the Supplementary Methods.

Intern physicians are randomized 1:1 to S-PATH availability or usual care for the duration of their approximately one-month CPAP rotation using permuted blocks of four.

The intervention is necessarily open label because clinicians know whether S-PATH is available. Effectiveness and safety outcomes are derived predominantly from routinely collected electronic data. Safety data are presented to the Data and Safety Monitoring Board using masked treatment-group labels unless unblinding is required to address a safety concern.

### 3.5 Usual care

Under usual care, clinicians determine whether to obtain a preoperative type and screen (T&S) using the institutional MSBOS, which provides procedure-based recommendations for preoperative blood testing. Most surgeons at the study site do not place their own T&S orders and rely on existing preoperative clinic protocols. S-PATH predictions are generated in the background for eligible cases but are not displayed to clinicians assigned to usual care.

### 3.6 Intervention

S-PATH automatically generates predictions from routinely available patient and procedure data and displays the predicted probability of intraoperative red-cell transfusion, factors contributing to the prediction, and a recommendation regarding preoperative T&S testing (Figure S1). Patients with predicted transfusion risk >3% receive a recommendation to obtain a preoperative T&S; this threshold was chosen because it achieved 96% sensitivity for identifying patients who needed transfusion in previous validation.^11,12^

Clinicians receive training regarding model development, validation, interpretation, and limitations before clinical use. Training emphasizes that S-PATH provides decision support and does not replace clinical judgment.

Because laboratory results obtained during the preoperative visit may change estimated transfusion risk, S-PATH predictions are recalculated after the visit and before surgery. Patients whose updated risk exceeds the 3% threshold and who do not already have a T&S completed are identified for clinical follow-up, and a T&S order may be placed for collection on the day of surgery when clinically indicated.

During intervention periods, clinicians retain access to all usual-care resources and additionally have access to S-PATH within the electronic health record.

The S-PATH interface and clinical workflow were refined before trial initiation using an iterative human-centered design process and silent deployment in the intended clinical population; additional details are provided in the Supplementary Methods.

### 3.7 Outcomes

An overview of study outcomes is shown in Table 1. Detailed outcome definitions are provided in the Supplementary Methods. Outcomes will be assessed using EHR data where possible.

**Table 1.** S-PATH trial objectives, outcomes, and planned analyses.

| **Category** | **Outcome** | **Definition** | **Analysis population** |
|---|---|---|---|
| Primary effectiveness | Preoperative T&S ordering | Placement of a preoperative type and screen (T&S) order by the participating preoperative clinic clinician for an eligible surgical case, including orders placed during the clinic visit or subsequent follow-up of that assessment. | All eligible surgical cases |
| Secondary effectiveness | Valid T&S at start of surgery | T&S resulted no later than 1 hour after anesthesia start and not expired at that time. Includes testing ordered by any member of the clinical team downstream of the preoperative clinic visit. | All eligible surgical cases |
| Secondary effectiveness | Intraoperative red-cell transfusion | Administration of allogeneic red cells during the surgical procedure. | All eligible surgical cases |
| Principal safety | Intraoperative red-cell transfusion without a valid preoperative T&S | Intraoperative allogeneic RBC transfusion in a case without a valid T&S at the start of surgery, using the same 1-hour grace period after anesthesia start. | All eligible surgical cases |
| Safety consequence | Emergency-release red-cell transfusion | Administration of emergency-release allogeneic RBC during surgery. | Cases meeting the principal safety outcome |
| Safety consequence | Transfusion reaction | Blood-bank–investigated and classified transfusion reaction, reported by category, with particular attention to hemolytic reactions. | Cases meeting the principal safety outcome |
| Safety consequence | Serious adverse event | Organ failure or mortality identified through manual chart review and reported by category. | Cases meeting the principal safety outcome |
| Additional safety | Subsequent-clinician T&S (“near miss”) | Intraoperative RBC transfusion in a case in which the preoperative clinic clinician did not order a T&S but a subsequent clinician ordered one in time for it to be valid at the start of surgery. | All eligible surgical cases |
| Implementation | Clinician–S-PATH concordance | Agreement between the clinician's observed T&S ordering decision and the S-PATH recommendation generated for the same case. | All eligible surgical cases |
|  |  | Concordance is also evaluated according to whether S-PATH recommends obtaining or foregoing T&S testing. |  |
| Implementation | Clinician–AI interaction | Comparison of observed clinician + S-PATH decisions with the S-PATH recommendation for the same surgical cases. The S-PATH recommendation is also evaluated prospectively across all eligible cases to characterize its utilization and potential safety profile independent of clinician uptake. | Intervention-period surgical cases for clinician + AI vs AI alone comparisons; all eligible cases for prospective evaluation of S-PATH |
| Implementation | Clinician experience | Perceived usability, understanding of S-PATH predictions, trust in the system, and barriers and facilitators to use, assessed using clinician surveys and semistructured interviews. | Participating clinicians |
| Resource utilization | Cost | Hospital-perspective assessment of T&S testing, intraoperative RBC utilization, and their associated costs from the qualifying preoperative assessment through completion of surgery. | All eligible surgical cases |

#### 3.7.1 Primary effectiveness outcome

The primary effectiveness outcome is whether the preoperative clinic clinician places a preoperative type and screen (T&S) order for an eligible surgical case. This includes orders placed during the preoperative assessment and subsequent orders arising from follow-up of that assessment, including orders placed for collection on the day of surgery.

#### 3.7.2 Secondary effectiveness and safety outcomes

Secondary effectiveness outcomes are the presence of a valid T&S at the start of surgery (i.e., including orders placed by downstream clinicians like the day of surgery anesthesia or surgical teams) and intraoperative allogeneic RBC transfusion. A T&S is considered valid if it has resulted no later than 1 hour after anesthesia start and has not expired at that time; unlike the primary outcome, this measure includes testing ordered by any member of the clinical team.

The principal safety outcome is intraoperative allogeneic RBC transfusion without a valid T&S at the start of surgery. Additional safety outcomes characterize potential consequences of inadequate preoperative preparation, including emergency-release RBC transfusion, transfusion reactions, and serious adverse events. A secondary “near-miss” outcome identifies transfused cases in which the preoperative clinic clinician did not order a T&S but a subsequent clinician obtained one in time for it to be valid at the start of surgery.

#### 3.7.3 Implementation outcomes

The principal quantitative implementation outcome is clinician–S-PATH concordance, defined for each eligible surgical case as agreement between the clinician’s observed T&S ordering decision and the S-PATH recommendation generated for the same case.

Concordance is also characterized according to recommendation direction to distinguish decisions to obtain testing when S-PATH recommends against testing from decisions to forego testing when S-PATH recommends testing. Exploratory analyses compare observed clinician + S-PATH decisions with consistent application of the S-PATH recommendation strategy alone. Clinician surveys and semistructured interviews assess usability, understanding of S-PATH predictions, trust, and barriers and facilitators to use.

#### 3.7.4 Resource use outcomes

Exploratory hospital-perspective resource-use outcomes include the number of T&S tests performed from the qualifying preoperative assessment through completion of surgery and the number of allogeneic red-cell units transfused intraoperatively.

### 3.8 Sample size and power

The prospective sample-size calculation was based on the NP cohort. Preliminary data suggested approximately 14 eligible surgical cases per clinician per month, a usual-care T&S ordering rate of approximately 71%, and an S-PATH–recommended ordering rate of approximately 46%. Assuming 32 NPs, approximately 4,032 surgical cases, an intraclass correlation coefficient (ICC) of 0.10, and two-sided α=0.05, the planned design provided >99% power to detect a difference in T&S ordering rates of 46% versus 71% in intervention vs usual care. Under more conservative scenarios with T&S ordering rates of 62% versus 71% and a higher ICC of 0.50, estimated power remained >84%.

Intern physicians provide additional randomized clusters and observations but were not included in these power calculations. As this is a real-world pragmatic study examining surgical cases within randomized clinician clusters, the analytic cohort will include all eligible surgical cases occurring during the relevant study periods rather than a fixed patient accrual target.

### 3.9 Statistical analysis

Analyses will follow the intention-to-treat principle, with eligible surgical cases analyzed according to the treatment condition assigned to the evaluating clinician regardless of their concordance with the S-PATH recommendation. Encounters contributed by clinicians during their individual wash-in periods will be excluded from the primary analytic cohort.

The primary estimand is the patient-average effect of clinician access to S-PATH versus usual care on preoperative T&S ordering. The principal effect measure will be the absolute difference in proportions for the outcomes of interest; marginal probabilities and risk ratios will also be reported with 95% confidence intervals. All analyses will be tested using a two-sided α=0.05. Secondary effectiveness, safety, implementation, subgroup, and exploratory analyses will not undergo formal multiplicity adjustment and will be interpreted as supportive or hypothesis-generating in nature. Details regarding the planned analyses are provided in the Supplementary Methods.

#### 3.9.1 Primary effectiveness analysis

The primary outcome will be analyzed using modified Poisson generalized estimating equations (GEE) with a log link and clinician as the clustering unit. The model will include fixed effects for treatment condition, categorical study month, clinician type, the NP characteristics used in covariate-constrained randomization, procedure-specific transfusion rate, and preoperative hematocrit. Several working correlation structures will be evaluated (e.g., exchangeable, independent, unstructured), with the optimal structure selected based on model fit indices. Because the number of clinician clusters is limited, we will also explore using a Kauermann–Carroll or Fay and Graubard finite-sample correction to the robust sandwich variance estimator with t-distribution–based inference, if found to meaningfully impact model estimation.^18^

Model-adjusted marginal probabilities under S-PATH and usual care will be estimated, from which adjusted differences in proportions and risk ratios with 95% confidence intervals will be derived. Unadjusted outcome proportions will also be reported.

#### 3.9.2 Secondary and safety analyses

Secondary effectiveness outcomes and the principal safety outcome will be analyzed using the same clinician-clustered GEE framework as the primary outcome, with marginal probabilities, differences in proportions, risk ratios, and 95% confidence intervals reported when event frequencies permit stable estimation. Rare safety consequences, including emergency-release RBC transfusion, transfusion reactions, and serious adverse events, will primarily be summarized descriptively among cases meeting the principal safety outcome and may be compared in a univariable fashion using Fisher’s Exact or Chi-Square tests as appropriate.

#### 3.9.3 Sensitivity and subgroup analyses

Prespecified sensitivity analyses will assess the robustness of the primary treatment effect among only the contemporaneously randomized Phase II NP cohort, separate analyses of NP and intern physician encounters, and alternative handling of wash-in periods.

Prespecified exploratory subgroup analyses will evaluate treatment-effect heterogeneity according to patient sex/gender, race, and surgical service.

### 3.10 Implementation and cost analyses

#### 3.10.1 Clinician: S-PATH concordance

The principal quantitative implementation analysis will evaluate whether making S-PATH available shifts clinicians’ T&S ordering decisions toward S-PATH recommendations.

Unadjusted concordance will be summarized as the proportion of clinician decisions agreeing with S-PATH; Cohen’s κ will also be reported as a descriptive measure of agreement beyond chance. Concordance between the clinician’s observed decision and the S-PATH recommendation will be compared between intervention and control conditions using clinician-clustered GEE models. Because baseline concordance may differ according to recommendation direction, analyses will also estimate concordance separately when S-PATH recommends obtaining versus foregoing T&S testing and evaluate whether the effect of S-PATH availability differs between these recommendation types. Exploratory analyses will examine clinician, patient, and procedure characteristics associated with discordant decisions.

#### 3.10.2 Clinician-AI interaction

Exploratory analyses will characterize clinician–AI interaction by comparing observed clinician + S-PATH decisions during intervention periods with the S-PATH recommendation alone for the same surgical cases. Comparisons will use the primary effectiveness and principal safety outcomes to characterize differences in performance produced by clinician + S-PATH decision-making versus the AI recommendation alone. Clinician-level variation in these comparisons will be explored descriptively.

S-PATH recommendations will also be evaluated prospectively across all eligible surgical cases, independent of observed clinician decisions.

#### 3.10.3 Clinician experience and qualitative analysis

All participating clinicians will be asked to complete surveys assessing usability, understanding of S-PATH predictions, and trust in the system using survey questions adapted from the Healthcare Systems Usability Scale,^19^ Acceptability of Intervention, Intervention Appropriateness, and Feasibility of Intervention Measures^20^ (see Supplemental Methods for questions). Clinicians will also be invited to participate in semi-structured exit interviews exploring their experiences with S-PATH and barriers and facilitators to use. Survey responses will be summarized descriptively. Interview transcripts will be analyzed using an inductive thematic approach with at least two investigators participating in coding and iterative development of the coding framework.

#### 3.10.4 Resource use and cost analysis

Healthcare resource utilization and associated direct costs will be compared between intervention and usual care conditions. Mean utilization and estimated costs per surgical case will be reported by condition, with adjusted differences estimated using clinician-clustered GEE models. Costs will be estimated using prespecified unit-cost assumptions described in the Supplementary Methods.

### 3.11 Safety monitoring and ethics

An independent Data and Safety Monitoring Board (DSMB) oversees participant safety, trial conduct, and data integrity. The DSMB reviewed the safety-monitoring plan before study initiation and conducted a prespecified midpoint review after Phase II using masked treatment-group labels. No interim hypothesis test of the primary effectiveness outcome was performed.

Clinician participants provide written informed consent. The study was approved by the Washington University Institutional Review Board (IRB# 202506199; first approved 9/2/2025), with a waiver of individual patient informed consent because the intervention was considered minimal risk and operates within routine clinical workflow without replacing clinician judgment.

## 4. Discussion

The S-PATH trial evaluates whether providing clinicians with an AI-based personalized transfusion-risk decision support can improve preoperative blood-ordering decisions compared with usual care. Although prior studies demonstrated the predictive performance and generalizability of the S-PATH algorithm,^6,12^ model performance alone does not establish clinical effectiveness. This pragmatic trial therefore evaluates S-PATH as clinical decision support integrated into routine preoperative care, with clinicians retaining final judgment over T&S decisions. The primary randomized analysis will determine whether S-PATH reduces T&S ordering, while safety analyses will assess whether reduced testing compromises preoperative blood preparation. The hybrid type 1 effectiveness-implementation design complements the primary evaluation with secondary analyses of clinician response to S-PATH recommendations, clinician–AI interaction, and implementation experience, allowing the trial to assess not only whether S-PATH changes practice, but also how its clinical effect is realized.

A distinctive feature of the study is that much of its potential benefit depends on selectively foregoing testing among patients at low transfusion risk. The consequences of these decisions are asymmetric: unnecessary testing primarily adds resource use, whereas not obtaining testing may raise concerns about delayed blood availability if unexpected transfusion is required.^11^ Therefore, the effectiveness and safety outcomes for this study are intended to be interpreted together. As exploratory analyses, the study will also evaluate whether access to S-PATH differentially shifts clinician decisions when S-PATH recommends obtaining versus foregoing testing, providing insight into how clinicians interact with recommendations when the perceived consequences differ. Comparisons will also contrast observed clinician + S-PATH decisions with consistent application of the S-PATH recommendation alone, characterizing how clinician judgment modifies the utilization–safety profile of the underlying AI strategy. These analyses aim to identify patterns of clinician–AI interaction associated with more effective decision-making and inform how AI-based decision support can be designed and implemented to complement clinician judgment.

Limitations include the single-center setting and institution-specific preoperative workflow, which may limit generalizability; the potential for secular trends related to the limited number of exposure steps; and possible contamination because clinicians assigned to different exposure groups practice within the same clinical environment. The trial is only powered for T&S ordering rather than rare downstream safety events.

In summary, the S-PATH trial will evaluate the effectiveness and safety of integrating personalized AI-based transfusion-risk decision support into routine preoperative care. Its findings may inform both preoperative testing practice and the broader design and evaluation of AI-based clinical decision support in healthcare.

## Data Availability

All data produced in the present study are available upon reasonable request to the authors, following anonymization.

## Trial registration

ClinicalTrials.gov: NCT07223853.

