## Supplemental Methods for "Protocol for a cluster-randomized trial of an artificial intelligence clinical decision support tool for preoperative blood management"

##### Table of Contents



| | |
|---|---|
| **Pretrial implementation and workflow development** | **2** |
| **Covariate Constrained Randomization** | **2** |
| **Outcomes** | **3** |
| Primary effectiveness outcome | 3 |
| Secondary effectiveness outcomes | 3 |
| Safety outcomes | 3 |
| Implementation outcomes | 4 |
| **Statistical analysis plan** | **5** |
| General principles and analysis population | 5 |
| Descriptive analyses | 5 |
| Primary effectiveness analysis | 5 |
| Missing covariate data | 6 |
| Secondary effectiveness outcomes | 6 |
| Safety analyses | 6 |
| Sensitivity analyses | 6 |
| Subgroup analyses | 7 |
| **Implementation analyses** | **7** |
| Effect of S-PATH availability on concordance | 7 |
| Predictors of clinician–S-PATH discordance | 7 |
| Clinician–AI interaction | 8 |
| Resource-use and economic analysis | 8 |
| Qualitative implementation analysis | 9 |
| **Data and safety monitoring** | **9** |
| **Protocol amendments** | **9** |
| **Survey Instruments** | **11** |
| Initial Survey | 11 |
| Final Survey | 12 |
| **References** | **14** |

#### Pretrial implementation and workflow development

Before initiation of the randomized trial, S-PATH was integrated into the institutional EHR and configured to generate predictions automatically from routinely available patient and procedure data. The clinical interface was designed to display the predicted risk of intraoperative red-cell transfusion, the patient and procedural characteristics contributing to the prediction, and a recommendation regarding potential need for preoperative T&S testing (Figure S1).

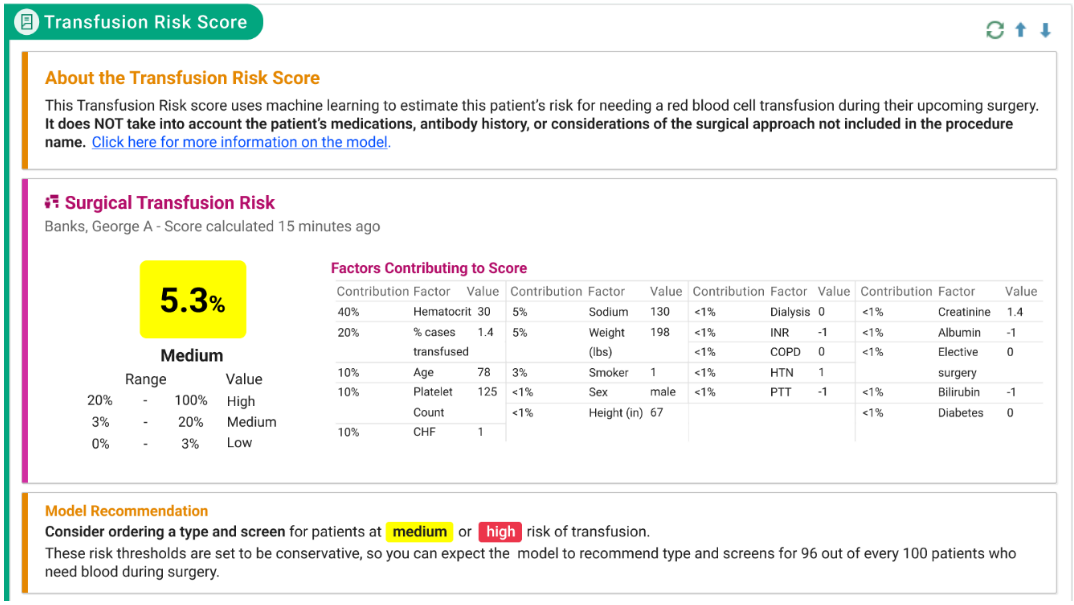

Transfusion Risk Score

**About the Transfusion Risk Score**

This Transfusion Risk score uses machine learning to estimate this patient's risk for needing a red blood cell transfusion during their upcoming surgery. **It does NOT take into account the patient's medications, antibody history, or considerations of the surgical approach not included in the procedure name.** Click here for more information on the model.

**Surgical Transfusion Risk**

Banks, George A - Score calculated 15 minutes ago

**5.3%**

**Medium**

| Range | Value |
| --- | --- |
| 20% - 100% | High |
| 3% - 20% | Medium |
| 0% - 3% | Low |

**Factors Contributing to Score**

| Contribution | Factor | Value | Contribution | Factor | Value | Contribution | Factor | Value | Contribution | Factor | Value |
| --- | --- | --- | --- | --- | --- | --- | --- | --- | --- | --- | --- |
| 40% | Hematocrit | 30 | 5% | Sodium | 130 | <1% | Dialysis | 0 | <1% | Creatinine | 1.4 |
| 20% | % cases transfused | 1.4 | 5% | Weight (lbs) | 198 | <1% | INR | -1 | <1% | Albumin | -1 |
| 10% | Age | 78 | 3% | Smoker | 1 | <1% | COPD | 0 | <1% | Elective surgery | 0 |
| 10% | Platelet Count | 125 | <1% | Sex | male | <1% | HTN | 1 | <1% | Bilirubin | -1 |
| 10% | CHF | 1 | <1% | Height (in) | 67 | <1% | PTT | -1 | <1% | Diabetes | 0 |

**Model Recommendation**

**Consider ordering a type and screen** for patients at **medium** or **high** risk of transfusion.

These risk thresholds are set to be conservative, so you can expect the model to recommend type and screens for 96 out of every 100 patients who need blood during surgery.

**Figure S1** – S-PATH CDS interface. Model predictions are generated from live patient data within the EHR without requiring clinicians to manually input data. A human-centered design process was used to refine this design with input from stakeholders.

The interface and associated clinical workflow were developed using an iterative human-centered design process. Twenty-nine stakeholders, including anesthesiologists, nurse anesthetists, preoperative clinic nurse practitioners, surgeons, and transfusion-medicine physicians, participated in semistructured interviews and scenario-based prototype evaluations. Usability and workflow issues identified through this process informed three rounds of interface refinement before trial implementation.

Before clinicians were given access to S-PATH, predictions were generated silently in the intended clinical population to evaluate operation of the deployed model and workflow. During an initial prospective validation period, S-PATH maintained approximately 95% sensitivity for identifying patients who subsequently required intraoperative transfusion, consistent with its intended high-sensitivity operating point.

#### Covariate Constrained Randomization

NPs are randomized 1:1 to early or late S-PATH access using covariate-constrained randomization implemented with the cvcrand package in R.[1] Candidate allocations were evaluated using an L1 balance metric based on:

- clinician age, modeled continuously;
- preoperative clinic experience, categorized as <1 year, 1–2 years, 3–4 years, or ≥5 years; and

- volume of in-person preoperative clinic assessments performed in the 3 months prior to study start, modeled continuously.

A total of 100,000 candidate randomization schemes were generated, with 1,000 constrained schemes retained for the randomized allocation.

#### Outcomes

All patient-level effectiveness and safety outcomes use the same denominator: eligible surgical cases that undergo surgery in a main operating room at the study site. Each surgical case is classified as having or not having each outcome. All outcomes are electronically collected from the electronic health record data warehouse unless otherwise indicated. Absence of a qualifying electronic event during the prespecified ascertainment window is interpreted as absence of the event.

##### *Primary effectiveness outcome*

The primary outcome is whether a participating preoperative clinic clinician places a preoperative T&S order for the eligible surgical case. This includes T&S orders placed during the preoperative assessment clinic visit and orders arising from subsequent follow-up of that assessment, including any orders to be collected on the day of surgery placed by preoperative assessment clinic staff.

##### *Secondary effectiveness outcomes*

- Valid T&S at the start of surgery, defined as a T&S that has resulted no later than 1 hour after anesthesia start and has not expired. This outcome includes T&S testing ordered by any member of the clinical team downstream of the preoperative clinic visit, including day of surgery anesthesia or surgery clinicians. This is a *secondary effectiveness outcome* that reflects type and screen ordering decisions by all members of the patient’s care team.
- Intraoperative red-cell transfusion, defined as administration of allogeneic packed red cells during surgery. This is a *secondary effectiveness outcome*, as lack of a type and screen may prevent discretionary intraoperative transfusion.

##### *Safety outcomes*

The principal safety outcome is intraoperative red-cell transfusion without a valid T&S at the start of surgery, defined with the same 1 hour grace period relative to anesthesia start. This is intended to capture the false negative rate, i.e., patients who required transfusion during surgery but did not have a preoperative type and screen completed.

The following secondary safety outcomes are measured among patients who experienced the principal safety outcome, as these represent potential clinical consequences of the need for transfusion without completion of preoperative pretransfusion testing:

- Emergency-release allogeneic red-cell transfusion during surgery. Emergency release blood may be administered if red cell transfusion is urgently indicated but a type and screen is not available. This outcome was originally designated as the principal safety outcome; however, at the prespecified midpoint DSMB review, it was determined to be too rare to provide an informative treatment comparison. The principal safety outcome was therefore revised to intraoperative red-cell transfusion without a valid preoperative T&S, while emergency-release transfusion was retained as an additional safety outcome

- Transfusion reactions, reported by category, with particular attention to hemolytic reactions as a potential consequence of emergency release blood use. Transfusion reactions are reported by clinical teams to the blood bank, and the transfusion medicine service investigates and classifies each transfusion reaction. These investigation reports are transmitted to the study team for adverse event reporting and outcome collection.

Serious adverse events, defined as organ failure or mortality. These outcomes are collected via manual chart review follow-up on patients experiencing the principal safety outcome and are reported by category.

Additionally, another secondary safety outcome is intraoperative red-cell transfusion for a surgical encounter in which the preoperative clinic clinician did not order a T&S but a subsequent clinician did. This outcome is intended to capture “near-miss” events, where a type and screen was not ordered by the preoperative clinic clinician or would not have been available based on the preoperative clinic clinician’s orders, but subsequently another clinician (e.g., day of surgery anesthesia team or surgery team) ordered a type and screen so it was active at the start of surgery, defined with the same 1h after anesthesia start grace period as the main safety outcome. This outcome was not originally specified at the start of the study, but was requested by the data safety monitoring board at the study midpoint meeting on July 20, 2026.

##### *Implementation outcomes*

Clinician–S-PATH concordance is the principal quantitative implementation outcome. For each eligible surgical case, concordance is defined as agreement between the clinician's observed T&S ordering decision and the recommendation generated by S-PATH for the same case. Because S-PATH recommendations are generated during both control and intervention periods but displayed only during intervention periods, concordance can be evaluated in both treatment conditions.

Concordance and discordance are also characterized according to recommendation direction. Discordant decisions are classified as either ordering a T&S when S-PATH recommends against testing or not ordering a T&S when S-PATH recommends testing.

Clinician-level implementation measures include clinician-specific T&S ordering rates, S-PATH-recommended ordering rates, overall clinician–S-PATH concordance, direction of discordant decisions, and changes in these measures over time during S-PATH exposure.

The original study protocol prespecified measurement of the frequency that clinicians viewed S-PATH predictions as a measure of implementation uptake. However, because S-PATH was implemented so that it is immediately visible within the standard preoperative assessment navigator when the patient's chart is opened, meaningful encounter-level measurement of clinician engagement with the tool was not feasible. This outcome is therefore not be analyzed as a measure of implementation uptake.

Clinicians also complete surveys assessing perceived usability, understanding of S-PATH predictions, and trust in the system around their period of intervention exposure and are invited to provide qualitative feedback regarding barriers and facilitators to S-PATH use.

### Statistical analysis plan

#### *General principles and analysis population*

The primary analysis will follow the intention-to-treat principle. Surgical cases will be analyzed according to the treatment condition assigned to the evaluating clinician, regardless of whether the clinician's observed ordering decision is concordant with the S-PATH recommendation. For the primary analysis, surgical cases evaluated by an NP during that clinician's one-month wash-in period will be excluded, whereas contemporaneous encounters evaluated by clinicians not undergoing wash-in (e.g., delayed-access NPs continuing usual care or rotating interns) will be retained.

The primary estimand is the patient-average intention-to-treat effect of clinician access to S-PATH compared with usual care on placement of a preoperative T&S order among eligible surgical cases.

The principal effect measure will be the absolute risk difference, defined as the difference in marginal probability of T&S ordering under S-PATH versus usual care.

The primary outcome is the sole effectiveness endpoint and will be evaluated using a two-sided $\alpha=0.05$. Secondary effectiveness, safety, implementation, subgroup, and exploratory analyses will not undergo formal multiplicity adjustment and will be interpreted as supportive or hypothesis-generating.

#### *Descriptive analyses*

Baseline clinician and patient characteristics will be summarized descriptively by treatment condition or randomized allocation sequence, as appropriate. Continuous variables will be described using mean and standard deviation or median and interquartile range, and categorical variables using counts and percentages.

Standardized differences will be reported to characterize the magnitude of between-group imbalance.

Unadjusted observed proportions of the primary outcome measure by treatment condition will be reported.

#### *Primary effectiveness analysis*

The primary outcome will be modeled using a modified Poisson GEE with log link, with clinician as the clustering unit. Several working correlation structures will be evaluated (e.g., exchangeable, independent, unstructured), with the optimal structure selected based on model fit indices.

The model will include:

- treatment condition;
- categorical study month;
- clinician type (NP versus intern);
- NP-specific clinician age;
- NP-specific categorical experience (<1, 1–2, 3–4, or ≥5 years);
- NP-specific preoperative clinic encounter volume in the 3 months prior to study start;
- procedure-specific transfusion rate;
- preoperative hematocrit; and

- an indicator for missing preoperative hematocrit.

The three NP constrained-randomization covariates will enter the pooled model as NP-specific adjustment terms because they were used to restrict the NP allocation but were not used in the intern randomization. Continuous NP variables may be centered at their NP-cohort means for model interpretation.

Procedure-specific transfusion rate and hematocrit were selected as patient-level adjustment variables because of their strong prognostic relationship with transfusion risk. Other laboratory variables used by the underlying S-PATH prediction model will not be included routinely in the primary treatment-effect model.

Because the number of clinician clusters is limited, we will explore using a Kauermann–Carroll or Fay and Graubard finite-sample correction to the robust sandwich variance estimator with t-distribution-based inference, if found to meaningfully impact model estimation.

Adjusted marginal probabilities under each treatment condition will be calculated using marginal standardization. For each eligible surgical case, predictions will be obtained under S-PATH and usual-care treatment assignments while holding other covariates at their observed values, and predicted probabilities will be averaged across the analytic population. Marginal probabilities in each treatment condition, the absolute risk difference (principal effect measure), and the corresponding risk ratio will be reported with 95% confidence intervals.

##### *Missing covariate data*

Missing preoperative hematocrit values will be replaced with the overall analytic-sample median hematocrit, and a missing-hematocrit indicator will be included in the adjusted model.

##### *Secondary effectiveness outcomes*

Valid T&S at the start of surgery and intraoperative RBC transfusion will generally be analyzed using the same GEE framework as the primary outcome, with marginal treatment-condition probabilities, risk differences, risk ratios, and 95% confidence intervals reported.

##### *Safety analyses*

The principal safety outcome, intraoperative RBC transfusion without an active preoperative T&S, will be analyzed using the same general GEE framework when the observed number and distribution of events support stable adjusted estimation.

Treatment-group counts and proportions, absolute risk differences, risk ratios, and 95% confidence intervals will be reported.

Emergency-release blood use, transfusion reactions, and serious adverse events are expected to occur infrequently and will primarily be summarized using unadjusted n/N and percentages by treatment condition. Absolute and relative effect estimates with confidence intervals may be reported when meaningfully estimable, but adjusted regression models will not be forced when sparse events make such estimates unreliable.

##### *Sensitivity analyses*

Prespecified sensitivity analyses of the primary treatment effect will include:

- restriction of analysis to the Phase II NP cohort, during which early-access and delayed-access NPs contribute contemporaneous intervention and control encounters; this

  analysis mimics a parallel-cluster study design and is anticipated to be less sensitive to temporal effects than the primary stepped-wedge analysis approach.
- separate treatment-effect analyses among NP and intern physician encounters;
- exclusion of all encounters occurring during calendar wash-in periods, rather than excluding only encounters contributed by clinicians who are themselves undergoing wash-in

##### *Subgroup analyses*

Prespecified subgroup analyses will evaluate heterogeneity of the treatment effect according to patient sex/gender, race, and surgical service using treatment-by-subgroup interaction terms.

Subgroup-specific marginal treatment effects and 95% confidence intervals will be reported. These analyses are exploratory and will not be adjusted for multiple comparisons.

#### Implementation analyses

##### *Effect of S-PATH availability on concordance*

A prespecified implementation analysis will evaluate whether making S-PATH available shifts clinicians' T&S ordering decisions toward S-PATH recommendations.

For each surgical case, the clinician's observed decision will be classified as concordant or discordant with the recommendation generated by S-PATH. Unadjusted concordance will be summarized as the proportion of clinician decisions agreeing with S-PATH; Cohen's $\kappa$ will also be reported as a descriptive measure of agreement beyond chance. Concordance will be compared between intervention and control conditions using the same general GEE framework as the primary effectiveness analysis, with the primary dependent variable modeled as a binary indicator of concordance (event of interest) or discordance.

Adjusted marginal probabilities of concordance and the absolute difference in concordance between treatment conditions will be reported with 95% confidence intervals.

Because we anticipate that baseline concordance will be substantially greater when S-PATH recommends obtaining a T&S than when S-PATH recommends against testing, concordance will also be evaluated separately according to recommendation direction. Heterogeneity of the effect of S-PATH availability will be examined using a treatment × S-PATH recommendation direction interaction.

Results will therefore provide estimates such as:

- concordance under usual care versus S-PATH availability when S-PATH recommends T&S; and
- concordance under usual care versus S-PATH availability when S-PATH recommends no T&S.

This analysis will determine whether availability of S-PATH changes clinical behavior in the direction of its recommendations.

##### *Predictors of clinician–S-PATH discordance*

Exploratory analyses will identify clinician, patient, and procedure characteristics associated with a clinician ordering decision that differs from the S-PATH recommendation. At the clinician level, age, clinician type (NP versus intern physician), years of preoperative clinic experience, and months of exposure to the S-PATH tool will be evaluated. At the patient level, S-PATH predicted transfusion risk, hematocrit, age, sex, and weight will be evaluated. At the procedure level, surgical service, procedure-specific transfusion rate, and surgeon will be evaluated.

These prespecified clinically relevant predictors will be individually evaluated in separate GEE accounting for clustering of encounters within clinicians, as described previously. Risk ratios and 95% confidence intervals will be reported without multiplicity correction and interpreted as hypothesis-generating.

##### *Clinician–AI interaction*

A prespecified exploratory analysis will evaluate whether decision-making by clinicians with access to S-PATH results in better decision performance than would be expected from use of the S-PATH recommendation strategy alone. Among intervention-period encounters, observed clinician + S-PATH decisions will be compared with the recommendations generated by S-PATH for the same surgical cases.

Performance will be characterized using the primary effectiveness and safety outcomes (i.e., frequency of preoperative T&S ordering and frequency of intraoperative red-cell transfusion without a preoperative T&S). These outcomes will be considered as complementary measures of the tradeoff between resource utilization and inadequate preoperative blood preparation.

We will additionally explore whether the relative performance of clinician + S-PATH decision-making versus S-PATH alone varies across clinicians. Clinician-level summaries will be used to characterize the direction and magnitude of differences in the utilization–safety profile between clinician + S-PATH decision-making and the S-PATH recommendation strategy alone, and whether these patterns are associated with clinician characteristics such as clinician type, experience, and responses to pre- and post-study surveys using descriptive statistics or regression models as appropriate

We will also evaluate the S-PATH recommendation strategy across all eligible surgical cases with prospectively generated predictions throughout the study, using the same effectiveness and safety outcomes. This analysis will characterize the utilization and potential safety profile of the S-PATH recommendation strategy independent of clinician uptake.

##### *Resource-use and economic analysis*

An exploratory hospital-perspective resource-use and cost analysis will evaluate blood-management-related resource utilization associated with the intervention. Resource utilization will be measured from the qualifying preoperative clinic assessment through completion of the index surgical procedure.

For each eligible surgical case, observed resource utilization will include:

- all T&S tests performed during the observation period; and
- the number of RBC units transfused intraoperatively.

Unlike the binary clinical effectiveness outcomes, a surgical case may contribute more than one T&S test to the economic analysis.

T&S testing will be assigned a hospital resource cost of $50 per test, selected as a pragmatic estimate within the range reported in US studies using activity-based, component-based, and institutional costing approaches.[2–6] Published estimates vary across institutions and costing methods,[7] and sensitivity analyses will evaluate a plausible range of T&S costs. RBC units will be assigned an acquisition cost based on the 2023 National Blood Collection and Utilization Survey, which reported a median hospital purchase price of $226 per leukoreduced RBC unit.[8] Costs associated with bedside transfusion administration, including personnel time and routine supplies, will not be included because these activities are generally incorporated into routine intraoperative care and are unlikely to represent material incremental costs attributable to the intervention.

For each treatment condition, we will report the mean number of T&S tests and RBC units transfused per surgical case, estimated T&S costs per case, estimated RBC acquisition costs per case, and combined blood-management-related costs per case. Unadjusted observed means will be reported together with the absolute difference in mean cost between treatment conditions. An adjusted absolute difference in mean cost per surgical case will be estimated using GEE with an identity link, clinician-level clustering, and categorical study-month fixed effects, with 95% confidence intervals. Cost differences may additionally be expressed per 1,000 surgical cases.

This analysis is intended to estimate selected direct blood-management-related hospital costs rather than total hospital costs or the full cost of transfusion. Economic results will be interpreted alongside the trial's clinical effectiveness and safety outcomes.

##### *Qualitative implementation analysis*

Clinicians who opt to participate will participate in semistructured exit interviews exploring their experiences with S-PATH and perceived barriers and facilitators to use. Interviews will be recorded and transcribed.

Transcripts will be analyzed using an inductive thematic approach. At least two investigators will participate in coding and iterative development of the coding framework. Codes will be refined as analysis progresses and grouped into higher-order themes, with disagreements or uncertainties resolved through discussion and consensus. Because the qualitative analysis is exploratory, themes will not be prespecified. Interviews will be conducted until thematic saturation is achieved.

#### Data and safety monitoring

An independent Data Safety Monitoring Board (DSMB) oversees participant safety, trial conduct, and data integrity. The DSMB met prior to study initiation to review planned safety outcomes and at the midpoint of the study (on July 20, 2026, after the conclusion of Phase II) for a prespecified interim safety review. Safety outcomes were presented using masked treatment-group labels with event prevalences and unadjusted binomial confidence intervals. Non-overlap of confidence intervals between treatment groups was used as an informal heuristic for identifying a potential safety signal warranting additional review, rather than as a formal statistical stopping boundary. No interim hypothesis test of the primary effectiveness endpoint was performed. Following review of the safety data, the DSMB recommended that the study continue, with the addition of the “near-miss” secondary safety outcome described in the main manuscript.

#### Protocol amendments

Four substantive protocol refinements occurred during trial conduct, prior to analysis. First, emergency-release red-cell transfusion, originally designated the principal safety outcome, was replaced by intraoperative red-cell transfusion without a valid preoperative T&S because emergency-release transfusion was expected to be too rare to support an informative treatment comparison. Second, the originally proposed formal noninferiority analysis of emergency-release transfusion was removed because the trial was not designed or powered to establish noninferiority for this rare outcome. Third, following the midpoint DSMB review, a “near-miss” safety outcome was added as described above. Fourth, encounter-level measurement of how frequently clinicians viewed S-PATH predictions was removed as an implementation uptake outcome because S-PATH displays automatically upon opening the preoperative assessment navigator, making view frequency uninformative.

### Survey Instruments

#### *Initial Survey*

Please rate your agreement with the following statements about using **S-PATH** in your clinical work based on the training you’ve received so far: (5-point Likert scale)

1. S-PATH fits well with the way I currently work
2. I found the information provided by S-PATH understandable
3. I found it easy to navigate through S-PATH
4. I can easily remember how to use S-PATH
5. I understand how S-PATH creates its recommendations
6. S-PATH's recommendations are consistent with clinical practices and standards
7. S-PATH includes all the relevant information I need
8. I believe the recommendations are reliable
9. S-PATH supports my decision rather than dictating it
10. Recommendations do not unnecessarily interrupt my workflow

What is your biggest concern about using the S-PATH tool in real workflow?

*Final Survey*

Please rate your agreement with the following statements about using **S-PATH** in your clinical work. (5-point Likert scale)

1. S-PATH helps me work more efficiently
2. I am able to provide better quality care for patients by using S-PATH
3. It is easier to make efficient decisions by using S-PATH
4. S-PATH helps improve patient outcomes
5. S-PATH helps prevent clinical errors

6. S-PATH fits well with the way I currently work
7. I found the information provided by S-PATH understandable
8. I found it easy to navigate through S-PATH
9. I can easily remember how to use S-PATH

10. I understand how S-PATH creates its recommendations
11. S-PATH's recommendations are consistent with clinical practices and standards
12. S-PATH includes all the relevant information I need
13. I believe the recommendations are reliable
14. S-PATH supports my decision rather than dictating it
15. Recommendations do not unnecessarily interrupt my workflow

16. Using S-PATH when placing T&S orders during my workflow was acceptable
17. Using S-PATH when placing T&S orders during my workflow was appealing
18. I like using S-PATH
19. I welcome using S-PATH

20. S-PATH was a good fit for supporting my T&S decisions
21. S-PATH was suitable for the patients I evaluate in clinic.
22. S-PATH was applicable to the T&S decisions I make in clinic.
23. S-PATH was a good match for my clinic workflow.

24. It was feasible to use S-PATH in my current T&S workflow
25. It was possible to use S-PATH as intended given my time and workflow constraints.
26. It was doable for me to use S-PATH in my current T&S workflow.
27. Using S-PATH as intended was easy for me to do.

What is the main reason you did or did not find S-PATH worth using?

What one change would make you more likely to keep using S-PATH?
